# Human Rift Valley fever virus exposure in Gambian communities with documented livestock transmission: a pilot sero-survey

**DOI:** 10.64898/2026.12.04.26369508

**Authors:** Alphonse Mendy, Mariama Drammeh, Momodou Sarr, Musa Ceesay, Modou Lamin Sanneh, Yassin Joof, Ndumbeh Saho, Karamo York, Ousman Ceesay, Essa Jarra

## Abstract

**Background:** Rift Valley fever (RVF) is a mosquito-borne priority zoonosis. Despite growing evidence of RVF virus (RVFV) circulation in livestock and people across West Africa, no human sero-epidemiological data exist for The Gambia to our knowledge. We investigated evidence of human RVFV exposure in communities where a previous livestock sero-survey found high cattle RVFV force of infection.

**Methods:** In 2023, we conducted a cross-sectional pilot sero-survey of 99 adults with livestock contact in six districts, recruited through convenience sampling. Samples were screened for RVFV and four other arboviruses by a custom multiplex real-time RT-PCR and subsequently tested for RVFV-specific IgG using a competitive-ELISA (reported Se=100% and Sp=98.49% against gold-standard neutralisation test). Seropositivity was described by district and age-group. Univariable Firth penalised-likelihood logistic regression, unadjusted and age-adjusted, were used to explore associations with demographic and livestock-related exposures.

**Results:** No sample was RT-PCR positive. Nine participants were RVFV seropositive (9.1%, 95% exact CI: 4.2–16.6). Seropositivity increased across age-groups (trend test, p=0.033). The odds of seropositivity increased 2.11-fold per standard-deviation of midpoint-derived age (12.92 years; 95% CI: 1.05–4.70; p=0.035). No livestock-related exposure was clearly associated with seropositivity, although butchers had the highest age-adjusted estimated odds (OR=4.34, 95% CI: 0.97–18.39).

**Conclusions:** This pilot provides preliminary serological evidence of past human RVFV exposure at the human-livestock interface in The Gambia. The small number of seropositive participants limits the precision of exposure-specific estimates and prevents identification of independent risk factors. Larger studies that integrate human, livestock and mosquito surveillance are needed to characterise human RVFV exposure and potential transmission pathways.

## Introduction

Rift Valley fever (RVF) is an emerging mosquito-borne zoonotic disease caused by Rift Valley fever virus (RVFV), an RNA virus in the genus *Phlebovirus* [1, 2]. The World Health Organisation (WHO) lists RVF as a priority disease for accelerated research and development of biologic countermeasures [3], because of its epidemic potential, substantial livestock-associated losses and risk of severe human disease [4]. RVF epidemiology is characterised by epidemic cycles, frequently associated with climatic and environmental conditions that favour *Aedes* and *Culex* mosquito emergence and abundance [5]. These epidemics are interspersed with prolonged inter-epidemic periods, during which low-level, cryptic virus circulation persists in animal and mosquito populations [6].

In livestock, infection can cause abortion storms and high mortality among young animals [7]. In people, infection is often asymptomatic or presents as an acute febrile illness, although severe manifestations, including haemorrhagic disease, hepatitis, retinitis and meningoencephalitis, can occur [8]. More than a billion people in sub-Saharan Africa are at risk of infection and the socio-economic impact of a RVF outbreak is estimated to range from losses of $5 to $470 million [9]. Human RVFV serological studies conducted between 1968 and 2016 reported a median seroprevalence of 5.9% (range: 0–81%) [10], although estimates vary considerably between populations, geographical settings and periods. In West Africa, Mauritania and Senegal are well known RVFV endemic countries with recurrent outbreaks, the most recent occurred between September 2025 and January 2026 [4, 11, 12]. Given their geographical proximity and shared regional livestock management and ecological systems, evidence from these two countries is therefore particularly relevant to The Gambia.

Despite this regional context, the extent of human RVFV exposure in The Gambia remains poorly understood. RVF was first reported in The Gambia in 2002, in a localised outbreak characterised by abortions in small ruminants and associated human deaths [13]. However, limited subsequent epidemiological investigation and reporting has followed after 2002, which likely reflects the inadequate surveillance infrastructure or under-reporting of cases to authorities – common challenges across sub-Saharan Africa [14]. In 2018, a laboratory-confirmed fatal RVF case involving a Gambian resident was reported to the WHO [15]. Taking the regional evidence together with the recognition of human cases associated with The Gambia, a largescale sero-survey investigated RVFV exposure in ruminant livestock in 2022. A substantial RVFV seroprevalence was detected in cattle, alongside a relatively high annual force of infection (12 infections per 100 cattle-years) [16] in the absence of a recognised outbreak.

Ruminants, particularly cattle, sheep and goats, are important amplification hosts in the RVFV transmission cycle [7]. Although human infection may occur through the bite of infectious mosquitoes, majority are through direct or indirect contact with infectious blood, tissues, organs, milk and other biological materials of ruminants [17–20]. Livestock-related activities such as herding, slaughter, assisting animal births, handling aborted materials and caring for sick animals can therefore create opportunities for occupational and household exposure [17, 21]. These activities are particularly relevant where livestock are kept close to residential compounds and animal handling takes place without adequate protective measures.

The present study was designed as an exploratory pilot study to ask whether people with livestock-related contact in Gambian communities with documented cattle transmission show serological evidence of RVFV exposure. It followed findings from an earlier livestock study during an inter-epidemic period and aimed to provide preliminary evidence of human RVFV exposure, describe the distribution of seropositivity in the sampled population and explore whether selected demographic and livestock-related characteristics warranted further investigation. Given the small sample size and low seropositivity, the study was not designed to provide a nationally representative human seroprevalence estimate or definitive estimates of exposure-specific risk.

## Methods

### Study area

This cross-sectional pilot serosurvey was conducted between June and July 2023 in livestock-owning communities across six districts: Jarra West, Kombo South, Sami, Upper Fuladu, Wuli East and Wuli West (Figure 1). The Gambia lies in the Sudano-Sahelian zone of West Africa, with a predominantly flat landscape [22]. Its climate is characterised by a unimodal rainy season (July–October; 650 to 1,200mm annual rainfall) followed by a prolonged dry season (November–June) [23]. Livestock production is central to rural livelihoods, contributing ∼10% of national GDP [24]. Ruminant livestock are predominantly managed under traditional systems integrated with crop agriculture. Daily livestock herding and the keeping of small ruminants within residential compounds create opportunities for frequent human-livestock contact.

**Figure 1:**
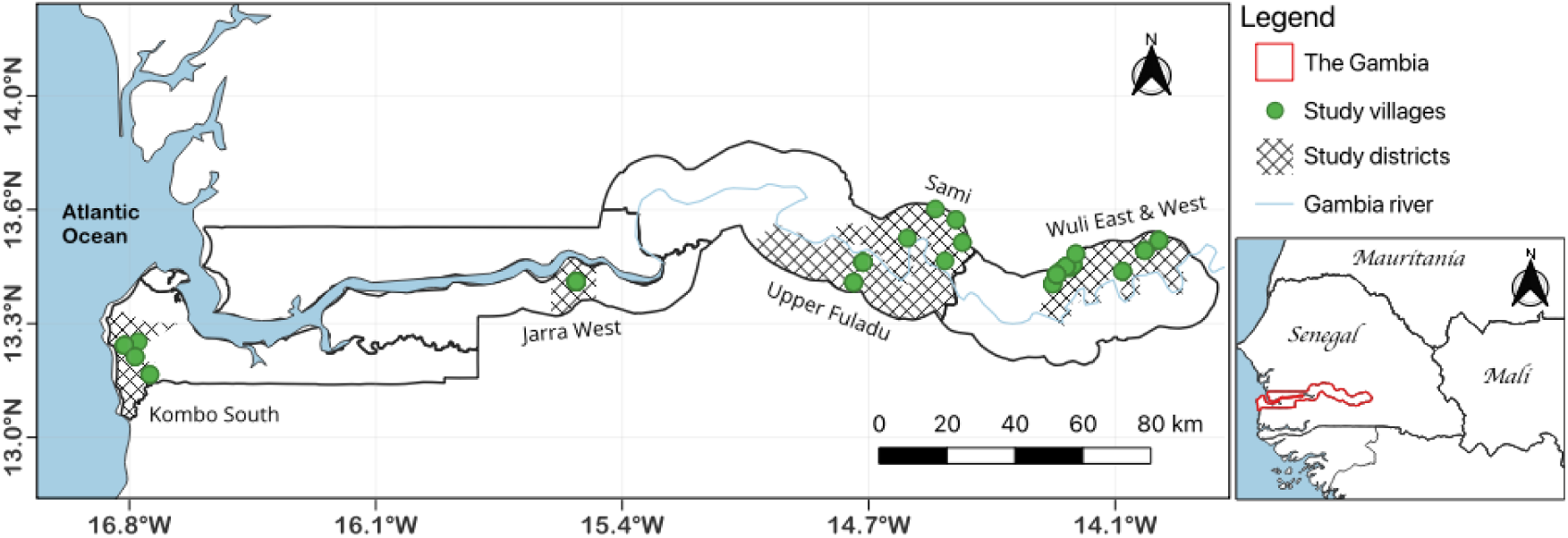
Map of The Gambia illustrating the location of villages (green dots) within districts (crossed lines) targeted for participant surveys and sampling.

The communities had previously participated in a large-scale livestock sero-surveillance study [16]. The human investigation was designed to complement these findings by examining RVFV exposure among adult humans with occupational or household contact with ruminant livestock.

### Study population and sampling

Participants residing within villages of the targeted districts were recruited through convenience sampling. Eligible individuals were adults involved in animal care or handling. The non-probability sampling strategy was appropriate for an initial investigation of possible human exposure at the human-livestock interface but may have introduced selection bias and limits the generalisability of the findings. Accordingly, the study was not designed to provide a nationally representative estimate of human RVFV seroprevalence.

### Questionnaire and exposure variables

Trained community health workers of the Ministry of Health administered a structured questionnaire in each participant’s preferred local language. It covered demographic characteristics, occupation, livestock ownership, contact and husbandry activities, protective behaviours, awareness of zoonotic diseases and their potential transmission pathways.

Questionnaire responses were re-coded into binary indicators (exposed/unexposed or yes/no) where appropriate. For the primary exploratory analysis, we selected seven livestock-related exposures and examined each individually: handling abortion materials, assisting animal births, contact with dead animals, butchering activities and slaughtering animals at home, herding and milking ruminants.

A composite livestock-contact score was then calculated for each participant by summing the primary livestock contact exposures above. A corresponding composite knowledge score also summed selected RVFV awareness and knowledge indicators. The resulting composite scores were categorised into tertiles representing low, moderate and high levels. They were treated as exploratory summaries and were not assumed to represent validated psychometric or biological exposure scales.

Age was recorded in categorical groups of 18–29, 30–39, 40–49, 50–59, 60+ years old. For analyses that required a continuous age variable, category midpoints were derived. The midpoint of 65 years was used for the open-ended 60+ years group – this was an analytical approximation rather than an observed age.

### Laboratory testing

Venous blood samples were collected from participants into EDTA-coated tubes and promptly transported under cool-chain conditions to the laboratory of the nearest regional referral hospital for processing. Plasma was separated by centrifugation and stored at −80°C to preserve RNA integrity. Viral RNA was extracted from plasma using the QIAamp Viral RNA Mini Kit (QIAGEN, Germany) following the manufacturer’s instructions and screened for five pathogens associated with febrile illness – RVF, dengue, West Nile, chikungunya and yellow fever viruses – using a custom multiplex real-time RT-PCR panel assembled from pathogen-specific TIB Molbiol LightMix^®^ Modular assays (Roche Diagnostics, Germany) according to the manufacturer’s instructions.

Plasma was subsequently tested for RVFV-specific IgG using the IDScreen^®^ Rift Valley fever Competition Multi-species ELISA (Innovative Diagnostics, France) following the manufacturer’s instructions. A 2021 external validation of the IDScreen RVFV c-ELISA assay occurred at a regional reference laboratory in neighbouring Senegal using a panel of 45 RVFV-positive and 133 RVFV-negative reference samples tested against the gold standard serum neutralisation test [25]. The sensitivity and specificity of the assay were estimated at 100% and 98.49%, respectively [26, 27].

### Ethical considerations

The study was approved by the Gambia Government/MRC Unit The Gambia Joint Ethics Committee (26750/RR/26898) (Supplementary File 1). All participants signed or thumb-printed an informed consent form before recruitment. Consent procedures emphasised voluntary participation, participant’s right to withdraw and anonymity of their data. Collaboration with local health workers of the Ministry of Health, who are familiar with and trusted by the communities, facilitated recruitment of participants.

### Statistical analysis

All analyses were conducted in R version 4.4.2. Analyses prioritised descriptive estimates and their uncertainty. Overall seropositivity was calculated with exact binomial (Clopper-Pearson) 95% confidence intervals (CI). The distribution of seropositive participants across districts was examined descriptively, and an exploratory Monte Carlo Fisher’s exact test (100,000 replicates) was used to assess evidence of an association.

A Cochran-Armitage style trend test was used to assess whether seropositivity increased across ordered age groups. Firth penalised-likelihood logistic regression [28, 29] was used to estimate the association between midpoint-derived standardised age and seropositivity. The odds ratio (OR) was expressed per one-standard-deviation increase in midpoint-derived age. Associations between risk exposures and seropositivity were explored using univariable Firth logistic regression models, first without adjustment and then adjusted individually for standardised midpoint-derived age. Exposure-specific OR and 95% profile penalised-likelihood CIs were obtained. Firth regression was selected to reduce small-sample bias and address potential separation arising from sparse outcome data. The analyses were exploratory and estimates were interpreted primarily in terms of their magnitude and precision rather than numeric statistical significance.

## Results

### Study population and diagnostic results

A total of 99 participants from twenty villages in six districts were included; only ten villages contributed more than three participants each. Most participants were male (89/99; 89.9%), 82 participants (82.8%) reported direct animal contact while 88 (88.9%) reported keeping animals close to their household or backyard. The sample therefore had substantial livestock contact, although it does not establish that all participants experienced the same intensity, duration or type of exposure.

No samples tested positive for any of the five pathogens screened by RT-PCR (Supplementary File 2). Nine of the 99 participants were RVFV IgG seropositive, an apparent seropositivity of 9.1% (95% exact CI: 4.2–16.6). However, the seropositive IgG c-ELISA samples were not independently confirmed by neutralisation test in this study. The median household size among the nine seropositive participants was 15.0 persons (interquartile range: 9–23).

### District-level distribution of seropositivity

Seropositive participants were identified in five of the six study districts (Table 1). The Monte Carlo Fisher’s exact test provided no evidence of an association between district and seropositivity (p=0.581). However, the small number of positive participants limited the ability to distinguish geographical differences from random variation.

**Table 1.** RVFV IgG seropositivity by district among 99 participants in The Gambia.

| **District** | **Positive / total** | **Seropositivity (%)** | **Exact 95% CI (%)** |
|---|---|---|---|
| Jarra West | 3 / 26 | 11.5 | 2.5–30.2 |
| Kombo South | 1 / 12 | 8.3 | 0.2–38.5 |
| Sami | 2 / 13 | 15.4 | 1.9–45.4 |
| Upper Fuladu | 2 / 14 | 14.3 | 1.8–42.8 |
| Wuli East | 0 / 19 | 0.0 | 0.0–17.6 |
| Wuli West | 1 / 15 | 6.7 | 0.2–31.9 |
| **Overall** | **9 / 99** | **9.1** | **4.2–16.6** |

### Age-specific seropositivity

Seropositivity increased across age groups, from 0% (95% CI: 0.0–19.5) among participants aged 18–29 years to 27.3% (95% CI: 6.0–61.0) among those aged 60+ years (Figure 2). The test for trend across ordered age groups estimated an increasing pattern (p=0.033). In Firth logistic regression, the odds of seropositivity increased by 2.11-fold per standard deviation (SD) increase in midpoint-derived age (12.92 years; 95% CI: 1.05–4.70; p=0.035).

**Figure 2:**
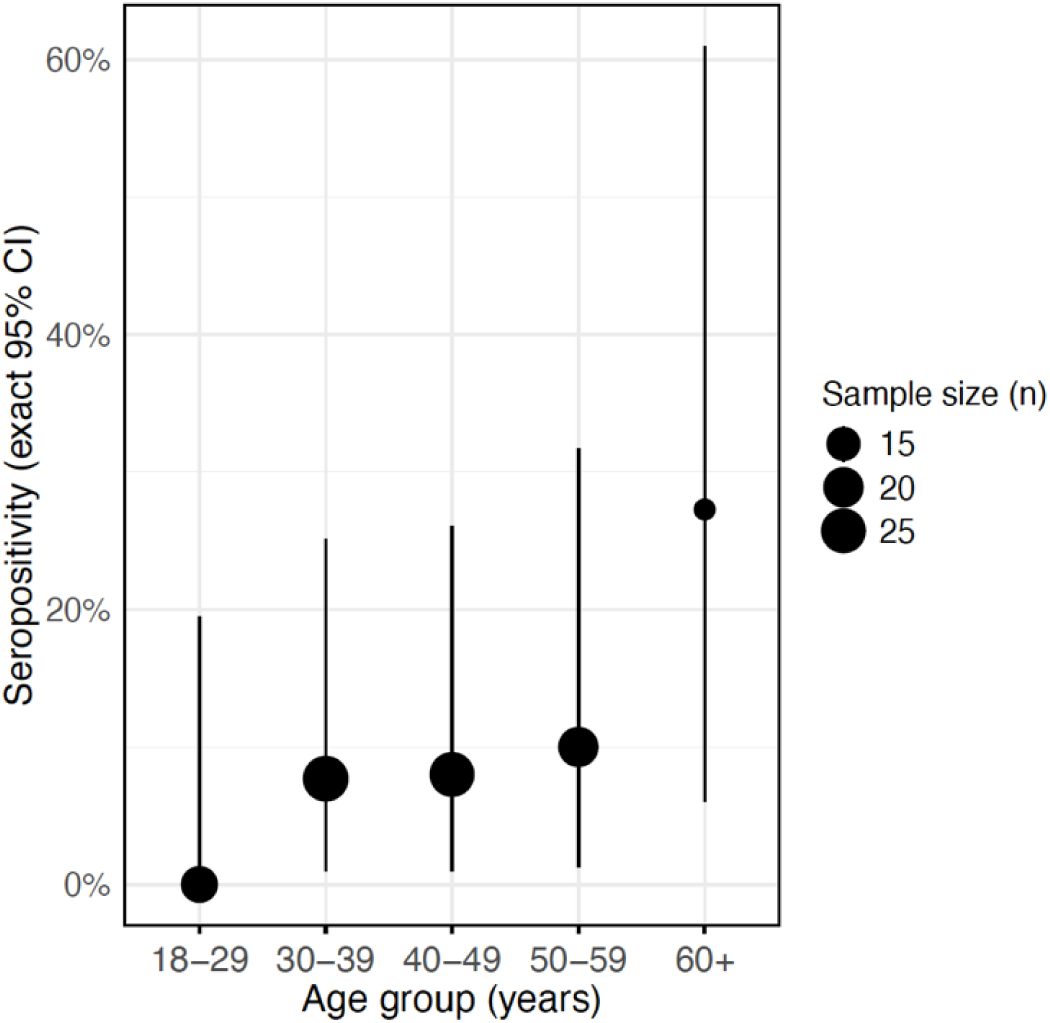
Apparent RVFV age-stratified seropositivity in humans in The Gambia overlaid as circles with size proportional to the number of participants sampled in that age group.

### Exploratory associations with livestock-related exposures and knowledge

All unadjusted and age-adjusted Firth regression estimates for the primary exploratory livestock-related exposures had considerably wide 95% CIs, indicating substantial uncertainty in the estimated associations. The composite livestock-contact and knowledge scores are instead analysed as summaries. RVFV seropositivity did not show a clear increasing trend across the tertiles of the composite livestock-contact score (p=0.488), with seropositivity of 8.3% (4/48), 6.5% (2/31) and 15.0% (3/20) in the low, moderate and high livestock-contact tertiles, respectively. In the Firth logistic regressions, neither the composite livestock-contact score nor the composite knowledge score was significantly associated with RVFV seropositivity (Figure 3). Each SD increase in the livestock-contact score was associated with 34% higher odds of seropositivity (OR=1.34, 95% CI: 0.69–2.79; p=0.394). Conversely, each SD increase in the knowledge score was associated with 18% lower odds of seropositivity (OR=0.82, 95% CI: 0.35–1.58; p=0.580). Neither association was statistically significant (Figure 3).

**Figure 3:**
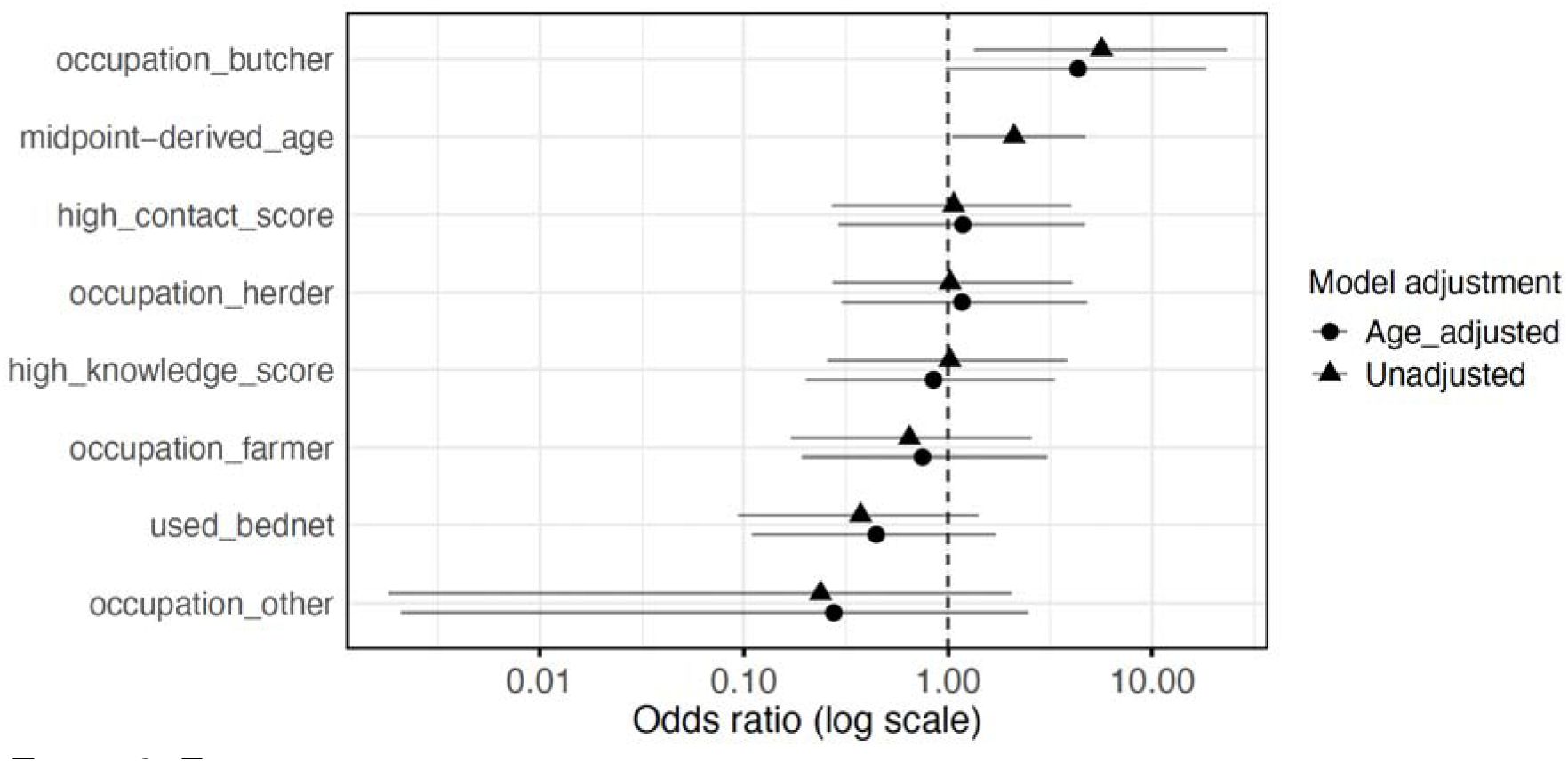
The unadjusted and age adjusted odds ratios of association between the high tertiles of the composite livestock-contact (high_contact_score) and knowledge (high_knowledge_score) scores; participant age group midpoint (midpoint-derived_age); participant occupation (occupation_); gender (gender_male); bednet use (used_bednet) and RVFV seropositivity from the univariable Firth penalised logistic regression. The dots are the estimated odds ratios, and the error bars are the 95% confidence intervals.

Among the exploratory exposures, occupation as a butcher had the largest unadjusted Firth logistic regression odds associated with seropositivity 5.66 (95% CI: 1.35–23.14). The corresponding age-adjusted estimate was 4.34 (95% CI: 0.97–18.39) (Figure 3). The age adjustment analysis was included to examine the potential influence on the distribution of exposures, although the limited number of outcomes prevents reliable assessment of confounding.

## Discussion

The pilot identified evidence of previous RVFV exposure among people with frequent livestock contact in The Gambia. To the best of our knowledge, it provided the first documented serological data on human RVFV exposure in the country. All the seropositive participants reside in communities where RVFV-seropositive ruminants had previously been identified. These findings therefore complement previous livestock surveillance data reporting RVFV circulation in Gambian ruminants [16] and highlight the need for an integrated One Health approach to surveillance. However, the observed seropositivity should be interpreted in the context of the study population and sampling strategy. Participants were recruited through convenience sampling, targeting people with frequent livestock contact and not representative of the general population. The co-occurrence of human-livestock RVFV seropositivity within the study communities is epidemiologically relevant. Nevertheless, the findings do not establish that individual infections resulted from direct contact with infectious ruminants or a shared local transmission cycle.

Although the c-ELISA assay used in this study demonstrated high reported RVFV IgG sensitivity (100%) and specificity (98.49%) against the serum neutralisation test, false-positive results cannot be entirely excluded, particularly in a population with low seropositivity. At the reported specificity, one to two false positives would be expected among 90 true negatives (0.0151 × 90 ≈ 1.4), which corresponds to a Rogan-Gladen-adjusted seroprevalence of about 7.7% (95% CI: 2.8–15.3). Confirmatory testing of positive samples using serum neutralisation would therefore have strengthened the findings. We also used the pilot activities to establish and implement the multiplex real-time RT-PCR assay for the detection of the five arboviruses. Therefore, the negative RT-PCR result should be interpretated with the consideration of the transient nature of viraemia of these five arboviruses following infection during which viral RNA may be detectable [30] in plasma. The absence of detectable viral RNA in the study samples does not exclude previous exposure or provide definitive evidence of the absence of these infections in the Gambian population.

Despite the small sample size in the study and the limitation of broadly comparing our c-ELISA results with those obtained in other studies, the RVFV seropositivity estimate in humans in The Gambia is generally consistent with other reports, including: 3.5% (n = 1,420) in Mayotte [31], 5.2% (n = 1,520) in Senegal [32] and 15% (n = 915) in Egypt [33]. Age-stratified seropositivity showed evidence of an increasing trend with a positive association between midpoint-derived age and the odds of seropositivity. This pattern is consistent with the possibility that older participants had greater cumulative opportunity for exposure to infectious ruminants and/or their products or mosquito vectors over time [19]. The higher seropositivity among older participants does not imply a higher current risk for acute RVFV infection [6].

The exposure analyses did not identify statistically clear associations between individual livestock-related practices and seropositivity. However, these practices are biologically plausible pathways for human infection because they involve contact with animal blood, tissues and other potentially infectious materials [34]. The relatively high odds ratio observed for the butcher occupation group potentially reflects this exposure risk. The lack of personal protective measures in slaughter facilities in The Gambia may have influenced the higher number of seropositivity among butchers in our study, which is consistent with findings elsewhere [21]. Higher knowledge scores regarding zoonotic diseases and transmission risks were associated with reduced odds of seropositivity, similar to Lernout *et al.,* [31], albeit not statistically significant.

The findings in our study are considerably relevant to the wider West African epidemiological context. Senegal has experienced recurrent RVF activity, including an outbreak in 2025 [11], and shares a land border with unrestricted livestock movements and trade with The Gambia. Genomic characterisation of RVF viruses from this outbreak confirmed persistent local transmission of a lineage circulating in the West Africa subregion since 2020 [12]. Although our study cannot link the observed human seropositivity to these regional outbreaks or predict the likelihood of an outbreak in The Gambia, it reinforces the need for strengthening national preparedness. A One Health surveillance approach integrating human, livestock and mosquito vector data is necessary to define the extent, spatial distribution and timing of RVFV transmission in The Gambia. These priorities are timely given ongoing international investment in RVF modelling and human vaccine research and development [35]. In practical terms, the 2025 outbreak in Senegal shows how quickly low-level inter-epidemic RVF circulation can escalate into a large-scale humanitarian event.

Several limitations should be considered. First, funding constraints restricted recruitment to few targeted livestock-owning communities and convenience sampling limits generalisability and may have introduced selection bias. Second, the small sample size and limited number of seropositive participants prevented reliable analysis of exposure-specific associations. Third, although human and livestock seropositivity were identified within the same communities, the study was not designed to establish individual-level transmission links. Finally, IgG seropositivity alone cannot establish when or where infection occurred. These limitations restrict the conclusions that can be drawn from the findings, but do not negate the value of documenting human RVFV seropositivity in a setting where the epidemiology of the disease remains poorly understood.

## Conclusions

To our knowledge, this study provides the first documented serological evidence of human RVFV exposure in The Gambia. The findings do not establish a national seroprevalence, direct livestock-to-human transmission or independent occupational risk factors. Rather, they identify an important gap in the human RVFV evidence base in The Gambia and justify larger human sero-surveys that integrate livestock and vector surveillance. Strengthening these complementary surveillance activities would improve understanding of RVFV exposure and support evidence-based public health preparedness in The Gambia.

## Acknowledgements

We thank the communities and individuals for participating in the study. We recognise the contributions of the community health workers of the Ministry of Health in The Gambia who conducted the field work.

## Author Contributions

A. M., O. C. and E.J. conceptualised the study; A. M., O.S., A.S. and K.D. coordinated and administered the field work; M. S., M. C., M. L. S., conducted the laboratory analysis; E.J. conducted the data analyses & visualisation; E.J. wrote the original draft with input from A.M. and O. C.; A. M. and K. Y. supervised the project; All authors reviewed, edited and approved the manuscript.

## Data Availability Statement

A minimal dataset that supports the findings of this study are publicly available at: https://doi.org/10.5281/zenodo.23858816.

