## Supplementary File 2 for "Human Rift Valley fever virus exposure in Gambian communities with documented livestock transmission: a pilot sero-survey"

[*] Corresponding author: jarraessa@yahoo.com (EJ)

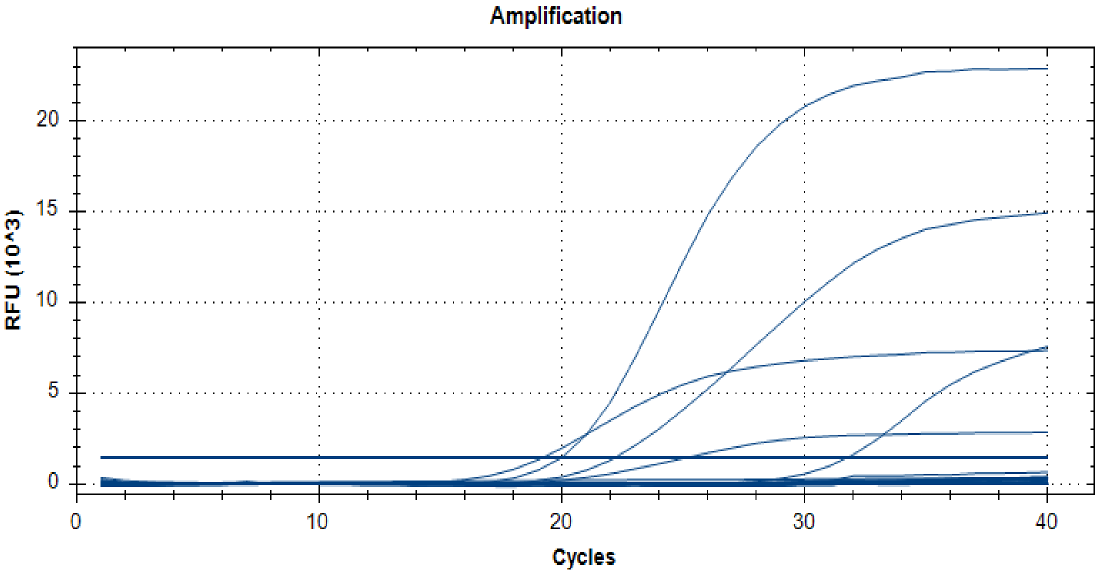

Amplification
RFU (10^3)
20
15
10
5
0
0
10
20
30
40
Cycles


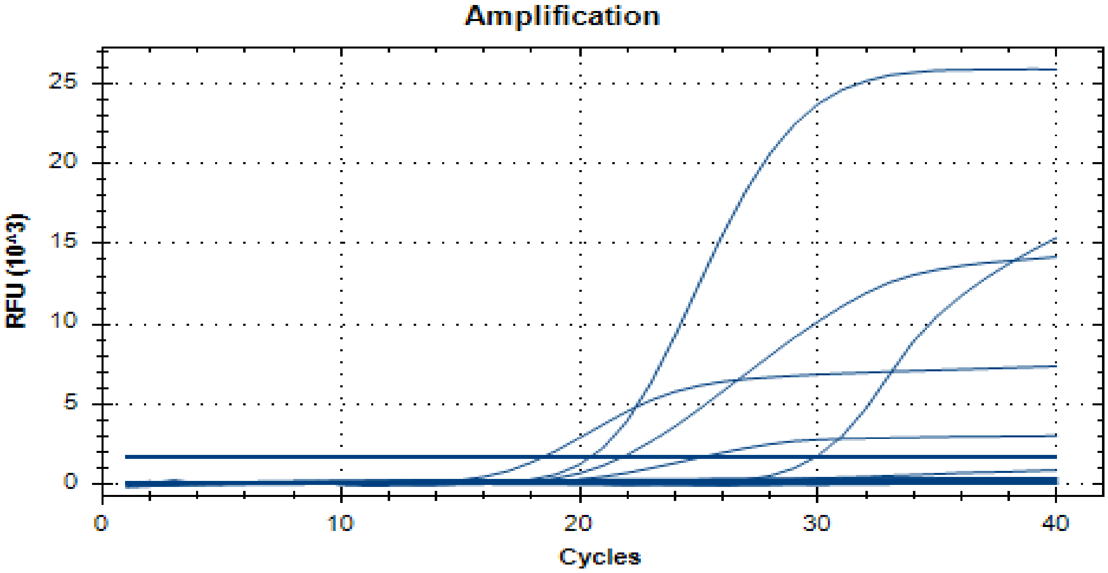

Amplification
RFU (10^3)
25
20
15
10
5
0
0
10
20
30
40
Cycles


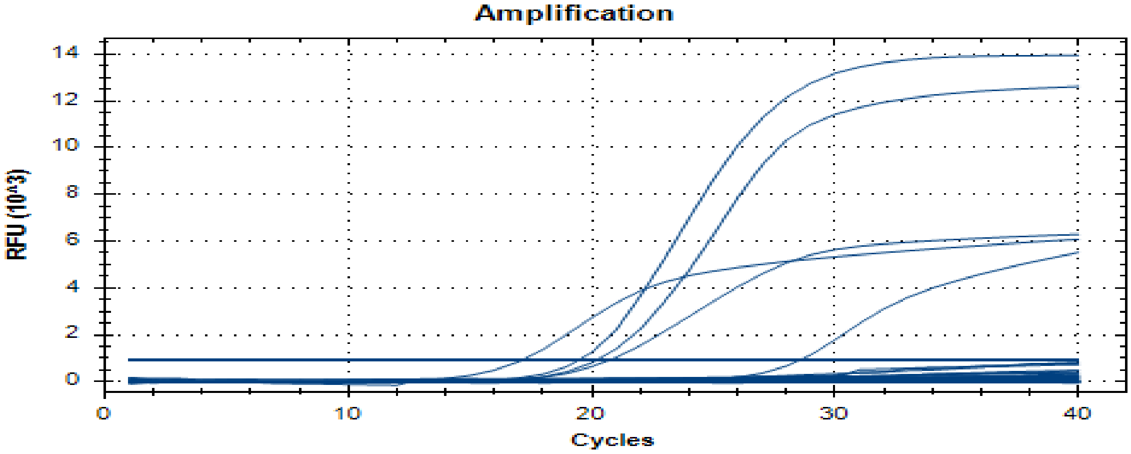

Amplification
RFU (10^3)
14
12
10
8
6
4
2
0
0
10
20
30
40
Cycles

**Supplementary Figure 1:** Amplification profiles of human plasma samples analysed using a custom multiplex real-time RT-PCR panel assembled from pathogen-specific TIB MOLBIOL LightMix® Modular assays. Amplification curves from three individual assay runs are shown. Positive and negative controls were included in each assay run to monitor assay performance. The amplification profiles of the five positive controls, representing the five arboviruses included in the panel (RVF, dengue, West Nile, chikungunya and yellow fever viruses), are also shown. The bold horizontal line indicates the assay positivity threshold. Samples meeting the pre-defined amplification criteria were classified as positive.
