## Supplementary File 1 for "Human Rift Valley fever virus exposure in Gambian communities with documented livestock transmission: a pilot sero-survey"

**The Gambia Government/MRC Joint**

### *ETHICS COMMITTEE*


C/o MRC Unit: The Gambia @ LSHTM, Fajara
P.O. Box 273, Banjul
The Gambia, West Africa
Fax: +220 – 4495919 or 4496513
Tel: +220 – 4495442-6 Ext. 2308
Email: ethics@mrc.gm


Dr Essa Jarra

University of Glasgow

14 April 2023

Dear Dr Jarra

**Study Title:** Epidemiology of Rift Valley Fever in The Gambia

**Project ID/ethics ref:** 26750

Thank you for addressing the queries raised by the Gambia Government/MRCG Joint Ethics Committee at its meeting held on 2 March 2023.

#### Confirmation of ethical opinion

On behalf of the Committee, I am pleased to confirm a favourable ethical opinion for the above research on the basis described in the application form, protocol and supporting documentation.

#### Approved documents

The final list of documents reviewed and approved by the Committee is as follows:

| Document Type | File Name | Date | Version |
| --- | --- | --- | --- |
| Covering Letter | Cover Letter for MRC ethics.27.03 | 05/04/2023 | 1.1 |
| Other | Protocol amendment sheet_SCC | 05/04/2023 | 1.1 |
| Other | Human Participant Information sheet ethics 27.03 | 05/04/2023 | 4.1 |
| Other | Informed Consent form for human participants SCC 20.01 | 05/04/2023 | 2.1 |

#### After ethical review

The Principal Investigator (PI) or delegate is responsible for informing the Ethics Committee of any subsequent changes to the application. These must be submitted to the Committee for review using an Amendment Form. Amendments must not be initiated before receipt of written favourable opinion from the Committee.

The PI or delegate is also required to notify the Ethics Committee of any protocol violations and/or Suspected Unexpected Serious Adverse Reactions (SUSARs) which occur during the project by submitting a Serious Adverse Event form. An annual report should be submitted to the Committee using an Annual Report Form on the anniversary of the approval of the study during the lifetime of the study. At the end of the study, the PI or delegate must notify the Committee using an End of Study Form.

All aforementioned forms are available on the ethics online applications website and can only be submitted to the committee via the website at: http://leo.lshtm.ac.uk. Additional information is available at: www.lshtm.ac.uk/ethics.

With best wishes

Yours sincerely

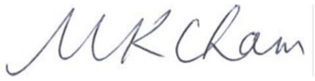


**Dr Mohammadou Kabir Cham**
**Chairperson, Gambia Government/MRCG Joint Ethics Committee**


**C/O MRC Unit The Gambia at LSHTM**
**PO Box 273 Banjul, The Gambia**
**West Africa**
**Switchboard (+220) 4495442/6 Ext 2308**
**Fax (+220) 4495919/4496513**
**E-mail: ethics@mrc.gm**
Intranet: http://mrcportal/Committees/SCC/SitePages/Home.aspx
Webpage:https://mrcportal.mrc.gm/Committees/SCC/SitePages/Home.aspx
